# Determinants of exertional breathlessness at high altitude

**DOI:** 10.64898/2026.12.02.26369205

**Authors:** B Talks, C Pollock, J Goves, S Baniya, R Bruce, S Clarke, T Clarke, S Davis, J Greig, K Joyce, P Mescall, TRJ Pattinson, C Simpkins, D Zhang, OR Runswick, KTS Pattinson

## Abstract

**Objective:** Breathlessness is increasingly recognised as a complex symptom, produced as the result of central processing of afferent stimuli in the brain. Neuroscientific theories suggest predictive mechanisms underpin this process. This study aimed to validate the real-world contribution of expectation mechanisms to perceived breathlessness during exercise at high altitude. We hypothesised that exertional breathlessness would not only be a function of hypoxia and exercise intensity, but also expected effort and affect.

**Methods:** Trekkers were recruited in Nepal (4410m) to complete a virtual reality cycling task alongside measures of cardiorespiratory physiology and self-reported psychological/symptom questionnaires. The virtual reality platform allowed for expected effort (visual gradient) to be independently manipulated from actual effort (modulated by pedal resistance gradient).

**Results:** 113 individuals participated in this study. Linear mixed-effects regression modelling showed that expected effort (β=0.25±0.05, 95% CI [0.15,0.36], p<0.001) independently contributed to exertional breathlessness, alongside actual effort (power; β=1.08±0.07, 95% CI [0.95,1.22], p<0.001), exercise duration (β=0.21±0.04, 95% CI [0.14,0.28], p<0.001), oxygen saturation (β=-0.36±0.14, 95% CI [-0.63,-0.09], p=0.009), and self-reported body awareness: MAIA attention regulation (β=0.43±0.19, 95% CI [0.07,0.79], p=0.020) and MAIA trusting (β=-0.31±0.16, 95% CI [-0.62, 0.00], p=0.49). Expected effort was also a significant, independent predictor of participants’ cycling power (β=9.08±0.86, 95% CI [7.39,10.77], p<0.001) and leg fatigue (β=0.19±0.05, 95% CI [0.09,0.30], p<0.001).

**Conclusions:** Expected effort contributes to perceived breathlessness and leg fatigue at high altitude, independently of other physiological and psychological factors. This highlights exercise expectations as a potentially treatable trait and presents virtual reality as a means to address them.

**Summary:** *WHAT IS ALREADY KNOWN ON THIS TOPIC:*

- Breathlessness is a complex symptom that often maps poorly to objective measures of cardiorespiratory physiology.
- Perceived breathlessness relies on prediction mechanisms within respiratory interoceptive centres in the brain, which are modulated by prior experiences and psychological factors.

*WHAT THIS STUDY ADDS:*

- Using an innovative virtual reality cycling platform in a large cohort of individuals, we have demonstrated the independent contribution of expectation and interoceptive awareness to perceived exertional breathlessness at high altitude, in addition to known physiological measures.

*HOW THIS STUDY MIGHT AFFECT RESEARCH, PRACTICE OR POLICY:*

- Our finding highlights effort expectation as a potentially treatable trait for improving exertional breathlessness.
- We present a virtual reality cycling paradigm that could be used to modulate effort expectations in both athletes and patients with chronic breathlessness.

## Introduction

Breathlessness is a common symptom during exercise, which can limit performance. Indeed, a fifth of athletes have a diagnosed respiratory condition (1). However, a third of athletes with unexplained respiratory symptoms have no physiological cause identified on comprehensive clinical assessment (2). This corresponds to the frequently observed disparity between objective measures of lung function and perceived breathlessness in patient populations with respiratory disease (3). Appreciating perceived breathlessness as the result of complex neural feedback loops between interoceptive centres in the brain may help explain this mismatch (4). This is supported by extensive functional magnetic resonance imaging (fMRI) studies, which have shown the importance of respiratory interoceptive networks (including the insula, anterior cingulate cortex, periaqueductal gray and prefrontal cortex) in the modulation of respiratory sensation and symptoms (3-7).

To handle the multitude of incoming sensory information, the brain is thought to rely on predictive processing, which is informed by prior experiences and can be modulated by other psychological factors (8-11). Expectation of breathlessness itself increased activity within respiratory interoceptive centres in previous fMRI studies, demonstrating how expectations can have a nocebo effect, exacerbating the symptom itself (3, 7). Importantly, these neural expectation pathways appear modifiable, with changes observed in patients with respiratory disease after a course of pulmonary rehabilitation (5). Observed fMRI differences between athletes and sedentary controls further support interoceptive pathways responding to training (6). Possibly related to increased ventilatory awareness, athletes demonstrate increased affective responses to breathlessness, which may in turn limit performance (12). This highlights breathlessness expectations as a potentially treatable trait for athletes experiencing breathing difficulties (13).

The hypobaric hypoxic conditions encountered on ascent to high altitude exacerbate the challenge of exertional breathlessness (14), and the continued contribution of expectation mechanisms to breathlessness in this physiologically stressed condition remains unstudied. As high altitude training, trekking, and sports increase in popularity, the mechanistic drivers of this common symptom warrant further investigation. The exercise limitations experienced by healthy individuals on ascent to high altitude also provide an interesting parallel to patient populations with cardiorespiratory disease at sea level, who often struggle to engage in exercise-based rehabilitation programmes (15, 16).

This study aimed to assess the determinants of exertional breathlessness at high altitude, to identify treatable traits, and provide real-world validation of theoretical models of breathlessness perception. We hypothesised that exertional breathlessness at high altitude would be determined by expected effort, in addition to exercise intensity/duration and oxygen saturation, and further modulated by self-reported measures of affect and body awareness.

## Methods

### Equity, Diversity, and Inclusion

The authors represent a range of ages, career stages and nationalities: three women and thirteen men. There were no gender or race exclusions to study participation, participant demographics are shown in Table 1. Gendered differences in symptom reporting were considered in the analysis.

**Table 1:** Summary of participant demographics, exercise experience, past medical history, and altitude exposure.

|  |  | **N** | **Median (Q1-Q3) or n (%)** |
|---|---|---|---|
| **Demographics** |  |  |  |
| Age, years |  | 113 | 33 (28 – 53) |
| Gender | Male | 113 | 71 (62.8) |
|  | Female |  | 42 (37.2) |
|  | Non-binary |  | 0 (0.0) |
| Ethnicity | White | 113 | 84 (74.3) |
|  | Asian |  | 24 (21.2) |
|  | Black |  | 0 (0.0) |
|  | Mixed |  | 2 (1.8) |
|  | Other |  | 3 (2.7) |
| **Exercise experience** |  |  |  |
| Godin Leisure-Time Exercise score, units (15 minutes) |  | 113 | 292 (188 – 374) |
| Regular cyclist, yes |  | 113 | 44 (38.9) |
| Cycling level | Occasional | 44 | 9 (20.5) |
|  | Regular |  | 21 (47.7) |
|  | Enthusiast |  | 14 (31.8) |
|  | Professional |  | 0 (0.0) |
| Hours per week |  | 43 | 3 (2-5) |
| **Health data** |  |  |  |
| Acetazolamide use |  | 113 | 64 (56.6) |
| Lake Louise Acute Mountain Sickness Scale |  | 113 | 0.00 (0 – 2) |
| Resting observations | Heart rate, bpm | 113 | 86 (77 – 93) |
|  | Systolic blood pressure, mmHg | 112 | 136 (123 – 148) |
|  | Diastolic blood pressure, mmHg | 112 | 91 (84 – 98) |
|  | Oxygen saturation, % | 113 | 86 (84 – 89) |
| Body mass index |  | 113 | 24.2 (22.6 – 26.3) |
| Past medical history | No comorbidities | 113 | 71 (62.8) |
|  | Anaemia | 107 | 7 (6.5) |
|  | Chronic breathlessness | 113 | 0 (0.0 |
|  | Chronic pain | 112 | 6 (5.4) |
| **Altitude history** |  |  |  |
| Trek start location | Lukla | 113 | 94 (83.2) |
|  | Phaplu |  | 11 (9.7) |
|  | Jiri |  | 1 (0.9) |
|  | Salleri |  | 4 (3.5) |
|  | Other |  | 3 (2.7) |
| Trek duration, days |  | 113 | 6 (5 – 6) |
| Days at 4410m, days |  | 112 | 1 (1-2) |

### Ethics Approval

This study was conducted in accordance with the principles of the Declaration of Helsinki and all participants provided informed written consent. This study was approved by the University of Oxford Tropical Research Ethics Committee (OxTREC Reference: 545-24) and the Nepal Health Research Council (Reference: 554-2024).

### Study Participants

Adult (≥18 years) healthy volunteers, who normally reside in a lowland area (<1000m) were recruited to take part in this study. Recruitment and testing took place in Dingboche (4410m), Nepal. Research participation involved a single session, composed of a virtual reality (VR) cycling task, self-report psychological/symptom questionnaires, and non-invasive cardiorespiratory measures described below. Exclusion criteria included significant cardiac, neurological, psychiatric, or metabolic disease and inadequate understanding of verbal and written English that would preclude informed consent.

### Virtual Reality Cycling Task

This study used a custom VR cycling simulation (Figure 1), which builds upon that used by Finnegan et al. 2023 (17). In brief, this involves using a static bike (S1) on a turbo trainer (KICKR Smart Trainer, Wahoo, Atlanta, USA) paired with an immersive VR headset (Meta Quest 3, Meta, Menlo Park, USA). The VR software was developed in Unity (version 2019.2.17).

**Figure 1.**
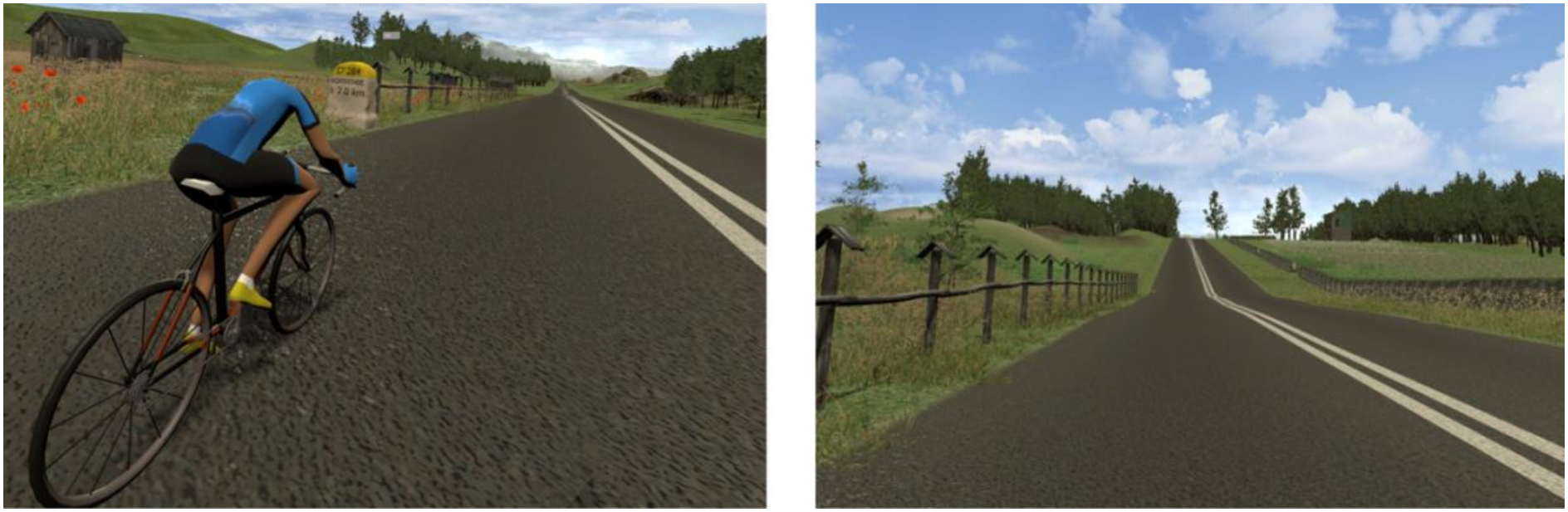
Images of the virtual world displaying the virtual rider (left) and landscape (right).

The simulation involved cycling through a rolling landscape and encountering several inclines. Participants were asked to maintain a consistent, self-selected cycling cadence throughout the simulation, which was visible to both them and the research team. They were permitted to change gears on the bike freely. During the simulation, concordance between the displayed (“visual”) and experienced (“pedal resistance”) gradient was varied according to the following protocol (Figure 2; S2). This discordance meant that participants cycled up a series of virtual slopes which appeared more or less steep than they actually were.

**Figure 2.**
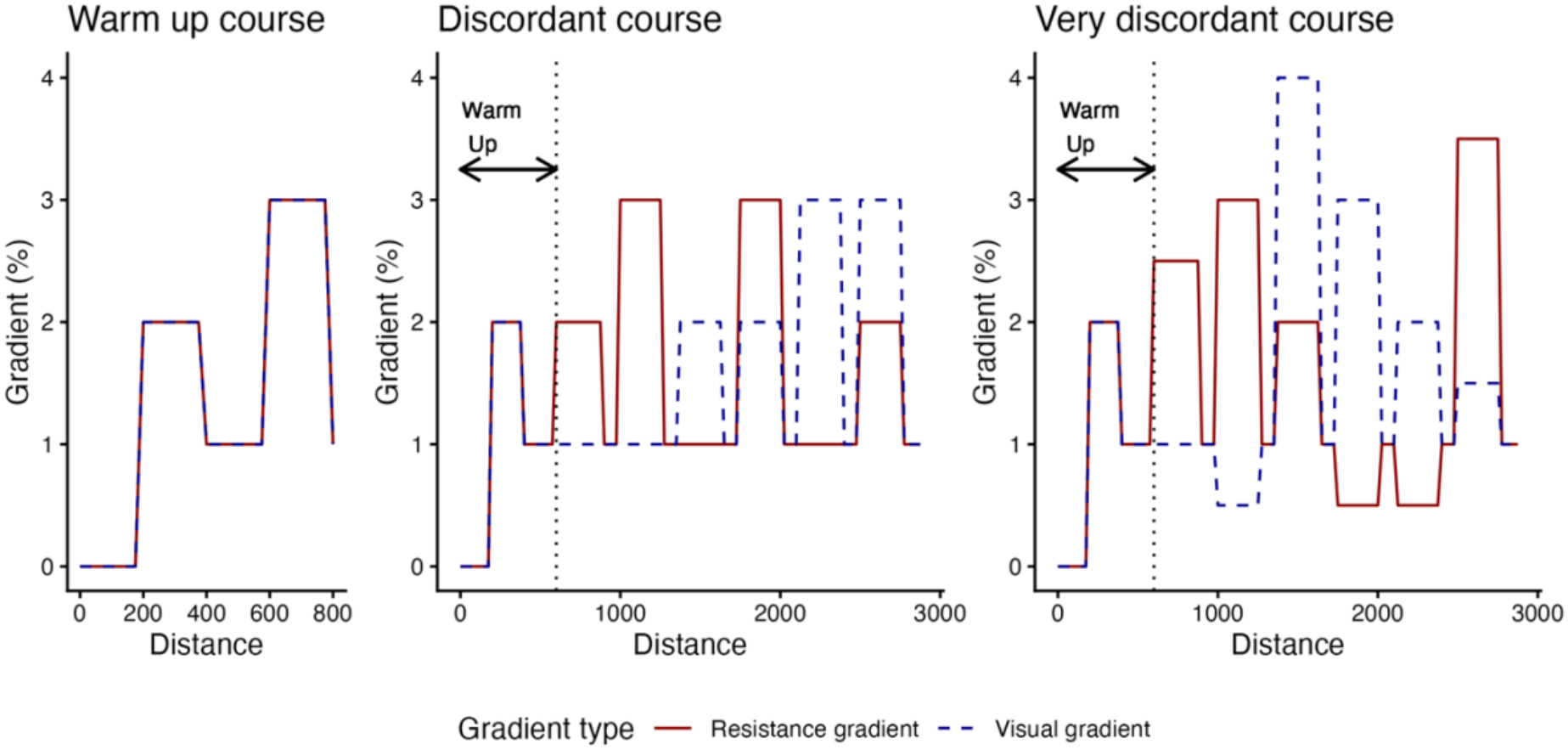
An outline of the test protocols for the warm-up, discordant, and very discordant courses: pedal resistance gradient and visual gradient are shown by the solid red line and dashed blue line, respectively. The order in which test slopes were encountered was randomly generated for each participant.

First, participants completed an 800m concordant warm-up course for familiarisation with the simulation, followed by two randomised test courses. Each test course had 47m of elevation, composed of a 600m concordant warm-up interval followed by six 300m test intervals, each separated by a 75m 1% gradient concordant interval (to smooth transitions between test intervals). In each test interval, the gradients of the slopes varied from 0.5-4%, and the degree of discordance between the displayed and resistance gradients varied from 1-2.5%. To test user tolerance of different degrees of discordance, one course was more discordant than the other in the test intervals (mean discordance 1.3% versus 2.2%). The order in which participants encountered the discordant and highly discordant courses was randomised, as was their starting point in the sequence of six test intervals within the courses (S2). A rating box appeared in the final 25m of each test interval asking participants to rate their breathlessness and leg fatigue on a Likert scale, from 1 (minimal) to 10 (maximal).

### Cardiorespiratory Measures

Non-invasive measures of resting blood pressure, pulse oximetry, respiratory rate, and heart rate were recorded at rest prior to completion of the VR cycling simulation. Additionally, participants were asked to provide a brief medical history, including current diagnoses and medications, as well as self-reported cycling experience level.

### Questionnaires

Participants completed a selection of self-report questionnaires before completion of the VR cycling task. These included questionnaires to assess their baseline psychological traits: Depression Anxiety Stress Scale (DASS) (18), Anxiety Sensitivity Index (ASI) (19), Health Anxiety Inventory (HAI) (20), Multidimensional Assessment of Interoceptive Awareness (MAIA) (21), Positive and Negative Affect Scale (22), and UK Biobank Neuroticism Scale (23). The Godin Leisure-Time Exercise Questionnaire (24) to assess baseline physical activity levels, and Lake Louise Acute Mountain Sickness Scale (25) to assess symptoms of acute mountain sickness (AMS).

After each VR cycling test, participants completed three questionnaires assessing simulation experience: the Simulator Sickness Score (26, 27), Presence Questionnaire (28), and Immersive Tendencies Questionnaire (28).

### Statistical Analysis

Statistical analysis was performed using R (V4.4.2). A statistical analysis plan was published in advance (osf.io/t326m). Theme one is the basis for this paper; themes two and three were not performed as planned due to the unexpectedly low incidence of AMS in this study (S5).

Wilcoxon tests were used to compare paired simulator sickness and presence questionnaires after each cycling course. The significance level was set at alpha=0.05, and a Bonferroni correction was applied for multiple comparisons (0.05/10=0.005). Effect size was calculated using a matched-pairs rank-biserial correlation.

In preparation for regression modelling, mean power was calculated for each test slope. All continuous data were centred and scaled before linear mixed effects regression (LMER) modelling. Model assumptions of linearity, normality of residuals and random effects, homogeneity of variance, and absence of multicollinearity or influential outliers were assessed.

First, we tested the contribution of expected effort (visual gradient) to exertional breathlessness. Actual effort (power), exercise duration, and resting oxygen saturation were also included as predictor variables, given their known relationship with breathlessness. We then sequentially tested whether prior cycling experience, or knowledge of the experimental design, modulated the effect of expected effort by including them as interaction terms. Given previously reported gendered differences in the relationship between anxiety and interoceptive performance (10), as well as breathlessness severity (29), we included gender in subsequent LMER models. Differences in interoceptive awareness and psychological factors are also increasingly recognised to contribute to breathlessness (4, 11, 30). To determine which questionnaire items to include in LMER modelling, we first performed a LASSO regression with cross-validation for feature selection. Stepwise backward elimination of questionnaire items using Akaike Information Criterion (AIC) was then performed for LMER model optimisation.

Secondly, we assessed the contribution of expected effort to power output. In particular, we sought to test whether the previously described relationship between power output and expected effort persists using subtler gradients in an exercise-limited population (17). Gender, age, and exercise duration were included as additional predictors known to affect power output. We then sequentially included prior cycling experience and knowledge of the experimental design as interaction terms to see whether they modulated the effect of expected effort on power.

For all LMER models, we included a categorical direction of discordance variable to account for the two different experimental conditions, in which visual gradient was either higher or lower than resistance gradient (Figure S1). A random intercept was fitted per participant to account for baseline differences in breathlessness and power. Effect estimates are reported as unstandardised effect estimates (β)± standard error, with 95% confidence intervals (CI).

## Results

### The Study Cohort

In total, 113 participants were recruited to take part in this study; their demographics, exercise experience, medical history, and altitude exposure are summarised in Table 1 (and Tables S1/S2). The majority of participants were commercial trekkers; however, 12/113 (10.6%) were members of the Birmingham Medical Research Society (BMRES), who were the group organising this study and had prior knowledge of the experimental design.

All 113 participants completed the psychological questionnaires (summarised in Table S3). There was minimal missing questionnaire data (10/19,323, 0.05% data points), which was imputed as the average score of aligned questions in that questionnaire/subscale. One participant did not proceed to the VR component of the study due to nausea, whilst a further three only completed one bike course due to fatigue. There were a small number of connection issues between the simulator software and turbo trainer during the experiments. This resulted in complete loss of data for four test courses from three participants, and exclusion of a further ten test slopes from five participants. A further two test slopes were excluded due to missing data on perceived breathlessness. In total, 40/1,283 (3.12%) test slopes were excluded from this study and data from 210 test courses by 111 participants were included in the subsequent analysis.

There was no significant difference in simulator sickness following completion of the discordant and very discordant simulator courses (Table S4). However, almost half the participants (47%) reported a poorer quality interface following completion of the very discordant courses, this did not reach significance (p=0.03) and had a medium effect size (r_rb_= 0.27, 95% CI [0.05,0.47].

### Breathlessness

Self-reported breathlessness and leg fatigue were highly correlated (Spearman’s rho 0.73, p<0.0001; Figure S2). Breathlessness was our primary symptom of interest (see S4 for leg fatigue analysis).

Prior cycling experience was associated with higher power output (β=10.45±2.47, 95% CI [5.61,15.30], p<0.001), but did not modulate the effect of expected effort (Table S11). Prior knowledge of the experimental design did partially attenuate the effect of expected effort on power output (Table S12): estimated regression slope for no prior knowledge (effect size =9.60±0.88, 95% CI [7.87,11.33]) versus prior knowledge (effect size =5.14±1.62, 95% CI [1.96,8.33]).

LASSO regression selected the following questionnaires: DASS anxiety, MAIA noticing, MAIA attention regulation, MAIA self-regulation, MAIA trusting, HAI and ASI. The subsequent LMER model (Table S7) was optimised with stepwise backward elimination of questionnaire items using AIC (Table S8). In this optimised model, higher expected effort increased breathlessness (β=0.25±0.05, 95% CI [0.15,0.36], p<0.001), as did higher actual effort (β=1.08±0.07, 95% CI [0.95,1.22], p<0.001), and exercise duration (β=0.21±0.04, 95% CI [0.14,0.28], p<0.001). The discordance condition in which visual gradient was less than resistance gradient was also associated with greater breathlessness (β=1.05±0.13, 95% CI [0.80,1.29], p<0.001). This reflects the higher resistance gradients encountered in this condition (Figure S1), which have a known relationship with actual effort (Figure 4), resulting in greater perceived breathlessness in this condition (Figure S3). Lower resting oxygen saturations were predictive of higher breathlessness (β=-0.36±0.14, 95% CI [-0.63,-0.09], p=0.009). Male participants reported less breathlessness (β=-0.98±0.29, 95% CI [-1.54,-0.42], p<0.001). Higher MAIA attention regulation, which describes individuals' self-reported ability to pay attention to body sensations, was associated with higher breathlessness (β=0.43±0.19, 95% CI [0.07,0.79], p=0.020). Whilst higher MAIA trusting, which is how safe one feels in their body, corresponded with lower breathlessness (β=-0.31±0.16, 95% CI [-0.62, 0.00], p=0.49). Neither MAIA self-regulation (β=0.32±0.18, 95% CI [-0.04,0.68], p=0.081), which describes an individual's ability to regulate distress associated with body sensations, nor DASS anxiety score (β=0.25±0.14, 95% CI [-0.03,0.52], p=0.079) reached significance in this model.

**Figure 3.**
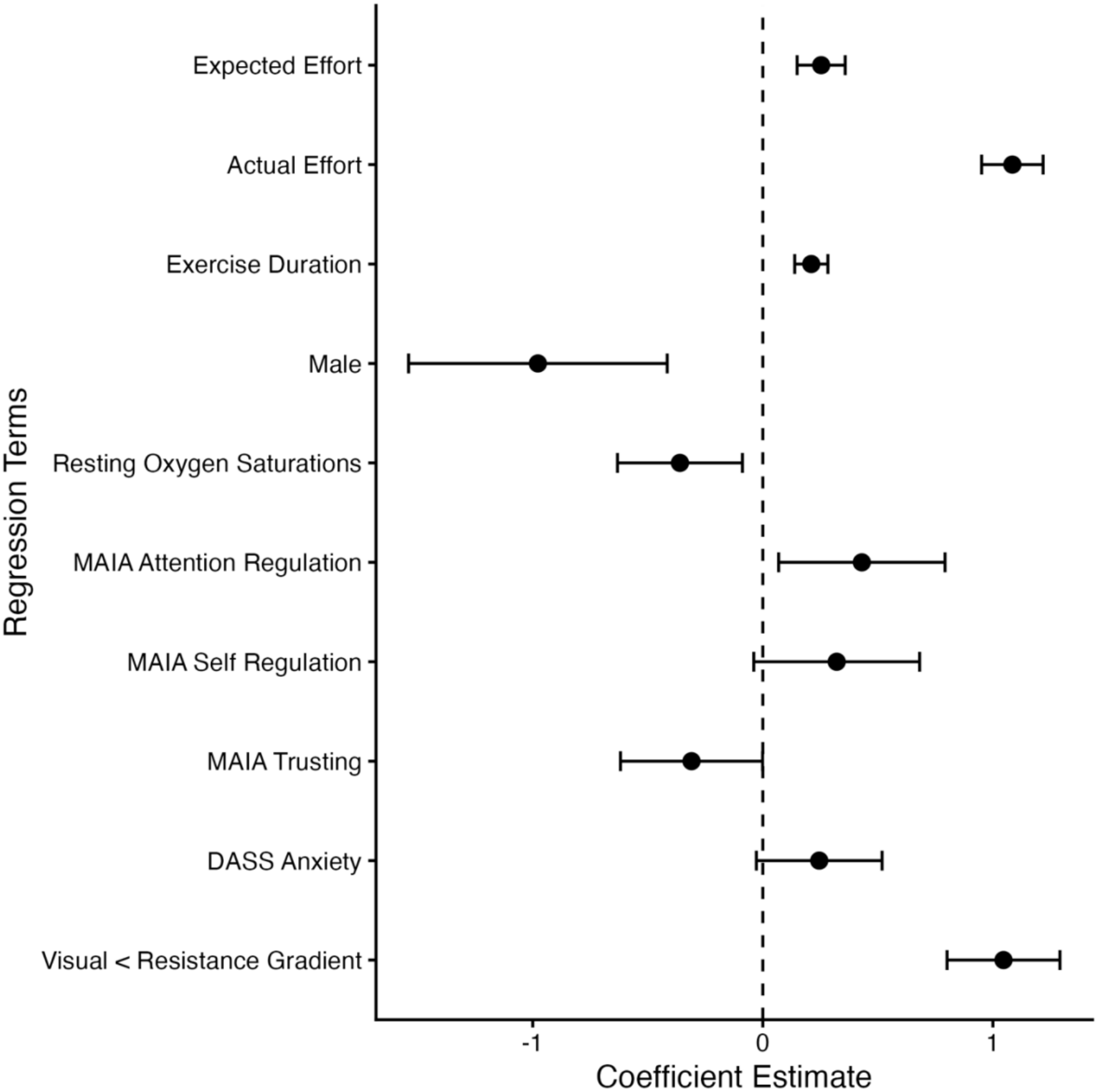
Coefficient estimates from linear mixed-effects regression model predicting exertional dyspnoea during VR cycling simulation. Conditional R2 = 0.76, marginal R2 = 0.35.

**Figure 4.**
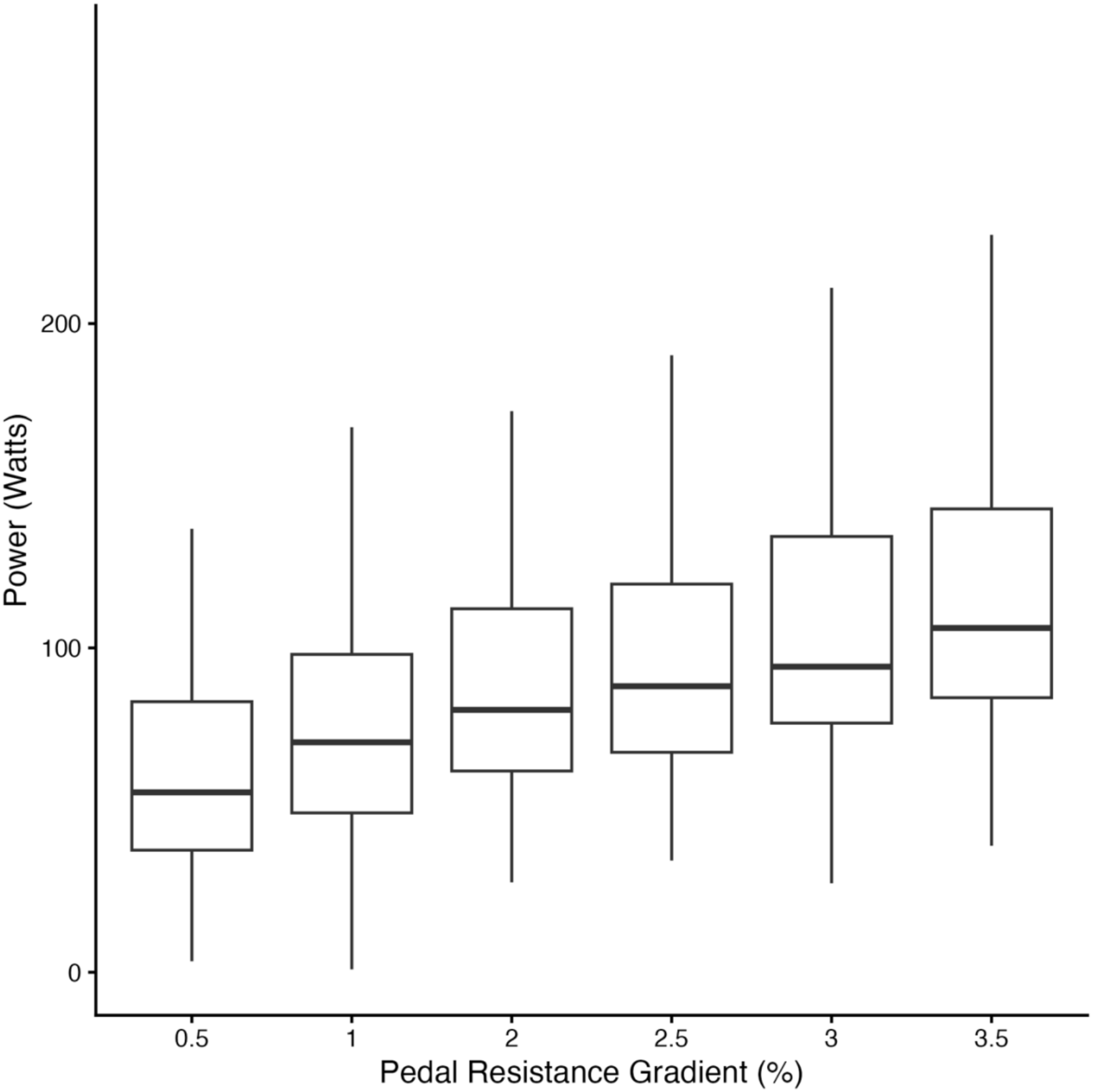
A boxplot showing pooled power output for all participants across all test courses by pedal resistance gradient.

### Power

Although participants were able to change gears throughout the experiment, increasing pedal resistance gradient increased power output (Figure 4, Table S9). This relationship was not modulated by cycling experience (Table S9).

Higher expected effort increased power output (β=9.08±0.86, 95% CI [7.39,10.77], p<0.001); Table S10. Male gender was also associated with higher power (β=35.79±5.44, 95% CI [25.13,46.46], p<0.001). Increasing age (β=-10.58±2.6, 95% CI [-15.75,-5.42], p<0.001) and exercise duration (β=-1.97±0.62, 95% CI [-3.19,-0.75], p=0.002) were associated with lower power output. In keeping with the finding of higher breathlessness when visual gradient was less than resistance gradient, power output was also higher in this condition (β=43.68±1.73, 95% CI [40.30,47.07], p<0.001)..

Prior cycling experience was associated with higher power output (β=10.45±2.47, 95% CI [5.61,15.30], p<0.001), but did not modulate the effect of expected effort (Table S11). Prior knowledge of the experimental design did partially attenuate the effect of expected effort on power output (Table S12): estimated regression slope for no prior knowledge (effect size =9.60±0.88, 95% CI [7.87,11.33]) versus prior knowledge (effect size =5.14±1.62, 95% CI [1.96,8.33]).

## Discussion

The main findings of this study are that expected effort and self-reported body awareness were independently predictive of exertional breathlessness at high altitude, alongside physiological parameters including oxygen saturation, actual effort, and exercise duration.

### Research Implications

The significant effect of expected effort on exertional breathlessness provides needed real-world validation of the role of expectation mechanisms in symptom perception during exercise in a large cohort (4, 9). It also validates similar observations from several earlier studies using VR cycling simulators in smaller cohorts (31-35), and demonstrates that even low visual gradients (between 0.5 and 4%) sufficiently manipulate expectations to affect perceived breathlessness; previous studies have used steeper gradients of 4-12%. Expectation of effort also significantly affected exertional leg fatigue, demonstrating the generalisability of expectation mechanisms across multiple symptom domains. Together, these findings show the potential of VR for research into poorly explained symptoms, providing a more accessible alternative to fMRI (36).

Previous work suggests that the impact of expected effort on perceptual experiences may correlate with interoceptive accuracy (35). We did not collect a measure of interoceptive accuracy in this study; however, we did show that self-reported measures of interoceptive sensibility, in the form of the MAIA Attention Regulation and MAIA Trusting subscales, were significant independent determinants of exertional breathlessness. These two subscales describe individuals’ self-reported ability to pay attention to body sensations and how safe they feel in their body, respectively. Importantly, interoceptive awareness was distinct from other affective domains, such as anxiety and depression, which have previously been the targets of negative randomised controlled trials of antidepressants for chronic breathlessness (37, 38). In this study, there was a non-significant association between higher levels of general anxiety and greater exertional breathlessness (Figure 3), which is consistent with previous observations that anxiety is associated with greater symptom burden in patients with respiratory disease (39).

### Clinical implications

Appreciating the contribution of effort expectations and body awareness to exertional breathlessness highlights them as potentially treatable traits for individuals preparing for high altitude trekking/sports.

The persistent contribution of effort expectations to exertional breathlessness in this study, even in the hypoxic conditions of high altitude, has potential significance for patients living with chronic breathlessness. Exercise-based rehabilitation programmes are a core part of managing this debilitating symptom, but often struggle with high dropout rates (15). VR may offer a platform to improve engagement in exercise-based rehabilitation by gamifying exercise, and early patient interventions have shown promise (40, 41). In particular, using discordant visual stimuli to modulate effort expectation may help address fear of breathlessness that can contribute to individuals avoiding exercise, leading to further deconditioning and symptom progression in a “dyspnoea spiral” (16).

Our finding that increasing expectation of effort independently increased actual effort during VR cycling, even for experienced cyclists and for those with awareness of the VR paradigm, shows the potential of manipulating effort expectations to enhance exercise experience and performance beyond rehabilitation. This builds upon preliminary studies, which have shown that participants will cycle faster in response to manipulating displayed speed (42), and may choose to exercise harder with immersive VR (34). Some individuals did report a poorer quality simulator interface after very discordant courses, in which there was a greater discrepancy between visual and pedal resistance gradients, highlighting the need for caution when developing deceptive visual cues to ensure they are within the bounds of believability.

### Limitations

Participants in this study were inherently a self-selected cohort of individuals choosing to participate in a research study whilst trekking in Nepal, and there was a bias towards individuals with an interest in cycling taking part: 44/113 (39%) of the cohort described themselves as a regular cyclist. However, participants did cover a wide range of ages (range 18-69 years) and physical activity levels, likely making the findings more generalisable than prior smaller studies (17, 31, 32, 34, 35). There were some technical difficulties working with immature research software in challenging conditions in the Himalayas, although these challenges were overcome, resulting in minimal data loss.

## Conclusions

This study demonstrates that expected effort independently contributes to both exertional breathlessness and leg fatigue, and can affect actual effort during exercise at high altitude. Even for participants with prior cycling experience and with knowledge of the deceptive VR cues. It also shows that expectation remains a significant, independent predictor of breathlessness at subtle visual gradients ranging from 0.5 – 3.5% and when presented alongside other potent breathlessness stimuli such as high altitude hypoxia. These findings highlight the need to recognise effort expectations as a potentially treatable trait for individuals planning high altitude travel/sport and present VR as a means to address effort expectations.

## Data Availability

Data will be made available upon reasonable request to the authors.

## Acknowledgements

We would like to acknowledge the collective contributions of the Birmingham Medical Research Expeditionary Society for organising this research expedition, with particular thanks to Kimberly Ashdown, Taea Scott, and Ewein Howes. We are also especially grateful to Mountain Legends and our local guides, who were invaluable to this work, in particular our Sardar Passang Temba Sherpa, and our guides Krishna Devkota, Chapter Sherpa, Bir Bhadur Rai, and Chewang Karma Sherpa. Thanks to Rebellion Group Limited for sharing 3D assets used in the virtual reality environment.

