## Supplementary material for "Determinants of exertional breathlessness at high altitude": S1/ S2/ S3/ S4/ S5

### S1. Cycle Ergometer Development

We developed a bespoke cycle ergometer for physiology research in remote areas. Key design considerations were simplicity of maintenance, assembly, disassembly, weight, and robustness for transport. A steel-framed Dawes Kingpin bicycle frame was modified with a MTB unicrown-inspired custom fork. This facilitated free-standing at normal ride height. The fork was removable for easy transport. A U-channel restraint supported the fork whilst preventing rotation. Long stem BMX handlebars and long seat posts allowed adjustment of height and reach to suit a wide variety of participants. All bolts required Allen keys for adjustment simplicity (excluding headset). The frame was cold set for compatibility with a Wahoo Kickr turbo-trainer. An 11-speed Shimano Deore drivetrain and 32-tooth chainring and 11-32-tooth cassette ensured a range of gearing to accommodate participants of varying exercise capacity. Brakes were not fitted. The total weight was ~10 kg.

### S2. Design of the virtual reality cycling task

The warm-up was composed of four 200m intervals of concordant cycling (i.e. visual gradient matches pedal resistance) in the order 0%, 2%, 1%, and 3%. A rating box appeared in the final 25m of each interval to record subjective breathlessness and leg fatigue.

Design and randomisation of the test courses is described in more detail below. First, six test intervals (slopes) were created for both the discordant and very discordant course. Then the sequence of presentation of the test slopes was manually ordered to avoid any abrupt transitions in gradient. Although the sequence of transition between the test slopes in each course was fixed, the starting point at which participants encountered them was randomised to generate six cyclic permutations of each course. This process was repeated to generate 150 iterations of each course, which were then assigned a unique identifier using a random filename generator. Discordant and very discordant courses were then randomly paired. The display order of discordant versus very discordant courses was also randomised per participant. Courses were then labelled with a 3-letter unique identifier and sequence order (A or B), so that both researchers and participants were blinded to their course assignment. A code list showing course type and slope order was saved to a remote server to allow data deconvolution after primary analysis.

### S3. Comparison to sea level

Six participants, who were all members of the BMRES completed this cycling task both in Birmingham, United Kingdom (140m) and Dingboche (4410m); see Figure S4. Power was compared between the two locations by fitting a linear mixed-effects regression model, with power output as the response variable, location and slope resistance as the fixed effects variables, and participant as a random effect (see Table S13). The model explained a substantial amount of the variance in the data, with a conditional R2 of 0.80 and marginal R2 of 0.49. As expected, being at high altitude significantly reduced power ($\beta=-33.01\pm3.91$, 95%

CI [-40.76 ,-25.27], $p<0.001$) and higher resistance levels on the turbo trainer significantly increased power ($\beta=25.43\pm1.73$, 95% CI [22.01,28.86], $p<0.001$). To assess relative power difference between high altitude and sea level, the same linear mixed-effects regression model was run a second time with power log-transformed. Back-transforming this estimate showed power to be an average of 23.7% lower (ratio=0.76, 95% CI [0.71,0.82], $p<0.0001$) at high altitude.

### S4. Leg Fatigue

Linear mixed-effects regression was performed to test predictors of exertional leg fatigue. Expected effort, direction of discordance, actual effort, exercise duration, and gender were fitted as fixed effects; each participant had a random intercept. This model’s conditional R2=0.80 and marginal R2=0.23. Higher expected effort ($\beta=0.19\pm0.05$, 95% CI [0.09,0.30], $p<0.001$), actual effort ($\beta=1.02\pm0.07$, 95% CI [0.88,1.16], $p<0.001$), and exercise duration ($\beta=0.30\pm0.04$, 95% CI [0.23,0.37], $p<0.001$) were associated with greater leg fatigue. Similar to exertional dyspnoea, men reported lower leg fatigue ($\beta=-1.27\pm0.35$, 95% CI [-1.96,-0.58], $p<0.001$) in this study. Similar to breathlessness, participants experienced greater leg fatigue in the discordance condition when visual gradient was less than resistance gradient ($\beta=1.02\pm0.16$, 95% CI [0.77,1.27], $p<0.001$), related to the higher resistance gradients encountered in this condition.

### S5. Acute Mountain Sickness

By performing our research at 4410m, we did expect a substantial proportion of our participants to have acute mountain sickness (AMS), which has been reported to affect up to half of individuals at a comparable altitude (1). Similar to breathlessness, AMS symptom severity is poorly explained by physiological measures of hypoxia (2, 3). Indeed, AMS symptom severity has previously been found to be more closely associated with sea level measures of anxiety, neuroticism, and agoraphobia than oxygen saturations (4). We therefore hypothesised that differences in body awareness and central expectation mechanisms may explain the observed disparity between AMS severity and physiological measures (theme 2 and 3 of the analysis plan). However, in our study only 15/113 participants had a Lake Louise AMS score of 3-5, classifying them as having mild AMS (5). We expect this reflects a recruitment bias, rather than the true rate of AMS at this altitude, and that individuals with worse AMS chose not to participate.

Previous work has suggested that interoceptive accuracy is associated with susceptibility to deceptive visual cues (6). We therefore devised the metric visual cue susceptibility (VCS) as a simulator-derived proxy for observed interoceptive accuracy. VCS was calculated by fitting a linear mixed-effects regression model predicting perceived breathlessness; visual slope gradient, discordance direction, power, and exercise duration were fitted as fixed effects; and random slopes and intercepts were calculated per participant (Table S15). The random slope was then extracted as that individual’s “visual cue susceptibility”.

Hierarchical cluster analysis was performed to explore possible relationships between Lake Louise AMS score, observed and self-reported measures of interoception, oxygen saturations, and psychological measures. First, variables were transformed so that higher values represented a more “negative” state, by multiplying relevant measures by -1. All variables were then centred and scaled, prior to calculating a correlation matrix using Pearson’s correlation coefficients and a distance matrix of the Euclidean distances between questionnaires. Hierarchical cluster analysis was performed on the distance matrix using Ward’s D2 method. The results of the hierarchical clustering are shown in Figure S5. The first cluster represents various measures of psychological distress and was composed of the UK Biobank Neuroticism Score, Health Anxiety Inventory, Anxiety Sensitivity Index, DASS Depression, DASS Anxiety, DASS Stress, and PANAS negative scales. The second cluster represents positive body awareness and consists of the MAIA noticing, MAIA emotional awareness, MAIA body listening, PANAS positive, MAIA trusting, MAIA attention regulation, and MAIA self-regulation. The third cluster includes Lake Louise AMS score, resting oxygen saturation, MAIA not worrying, visual cue susceptibility (VCS), and MAIA not distracting. Given that none of these measures strongly correlate with one another, this cluster is considered to be variables with weak associations in our dataset. The lack of association between Lake Louise AMS score and any of the psychological measures recorded in this study differs from previous work (4) and is likely explained by the low levels of AMS observed in this study, making it underpowered to detect such associations.

Next, we explored whether any of these variables may be predictive of Lake Louise AMS score. First, LASSO regression with cross-validation was performed for feature selection prior to linear regression modelling. The selected variables were resting oxygen saturation and the DASS anxiety, MAIA not worrying, MAIA emotional awareness, Health Anxiety Inventory, and PANAS Positive scales. Overall, the model only explained 13% of the variance in AMS ($R2=0.13$, adjusted $R2=0.08$, $F(6,104)=2.53$, $p=0.025$) and none of the variables were significant predictors of AMS (Table S16).
