## Supplementary material for "Determinants of exertional breathlessness at high altitude": Figure S1/ S2/ S3/ S4/ S5

### Supplementary Figures

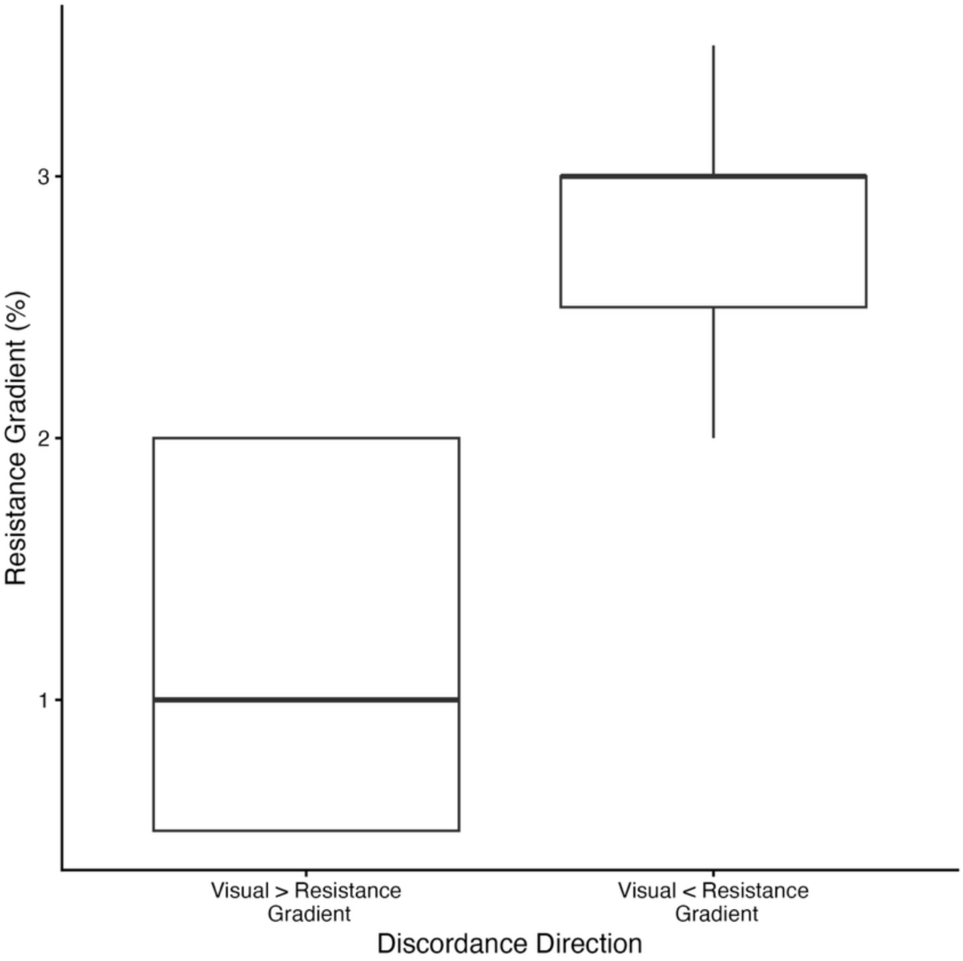


**Figure S1:** Boxplot showing the different resistance gradients experienced during the two experimental conditions when visual gradient was higher than or lower than resistance gradient.

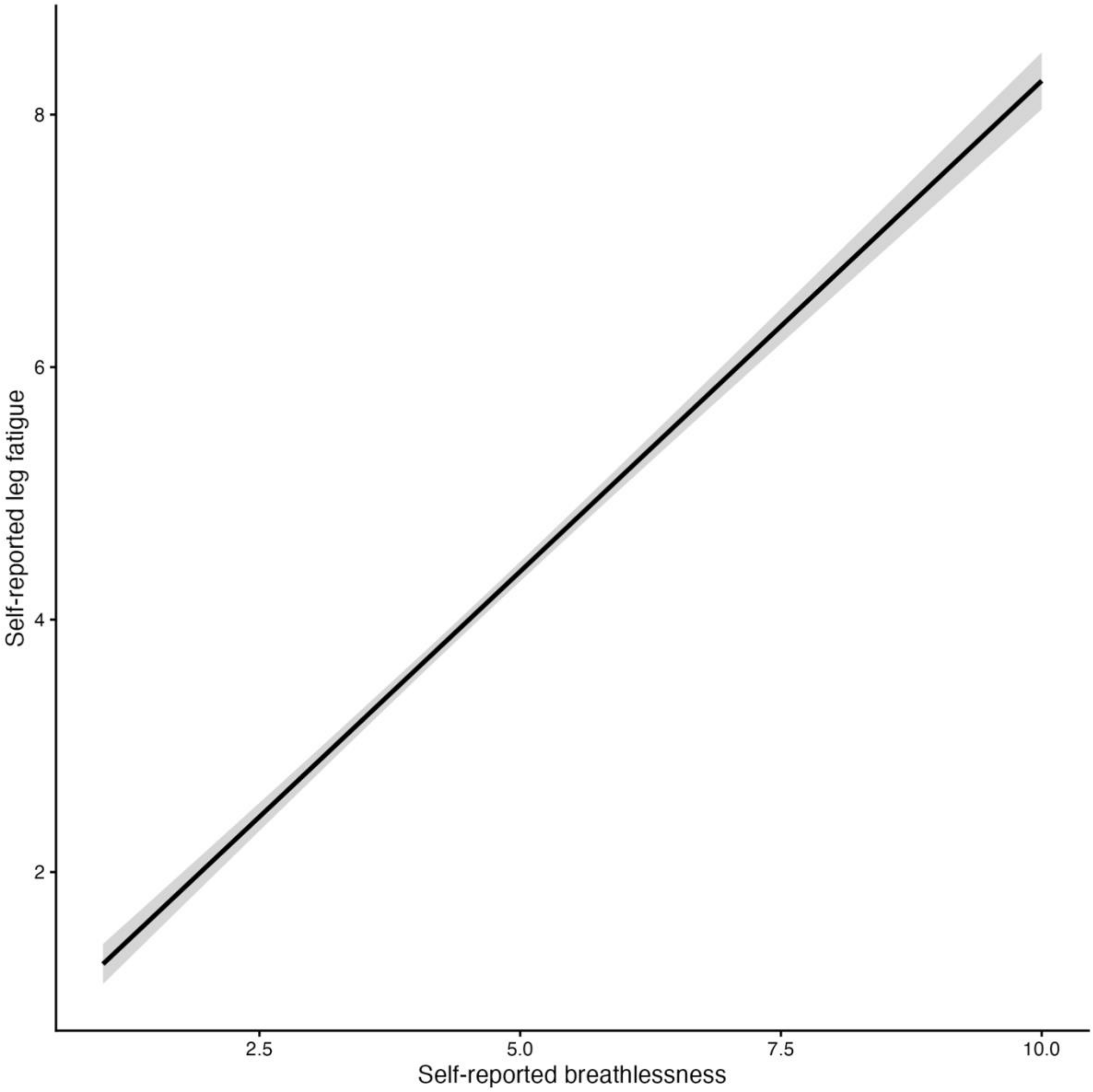


**Figure S2:** Self-reported breathlessness was highly correlated with self-reported leg fatigue (Spearman’s rho 0.73), as shown by the linear regression line with shaded 95% confidence intervals.

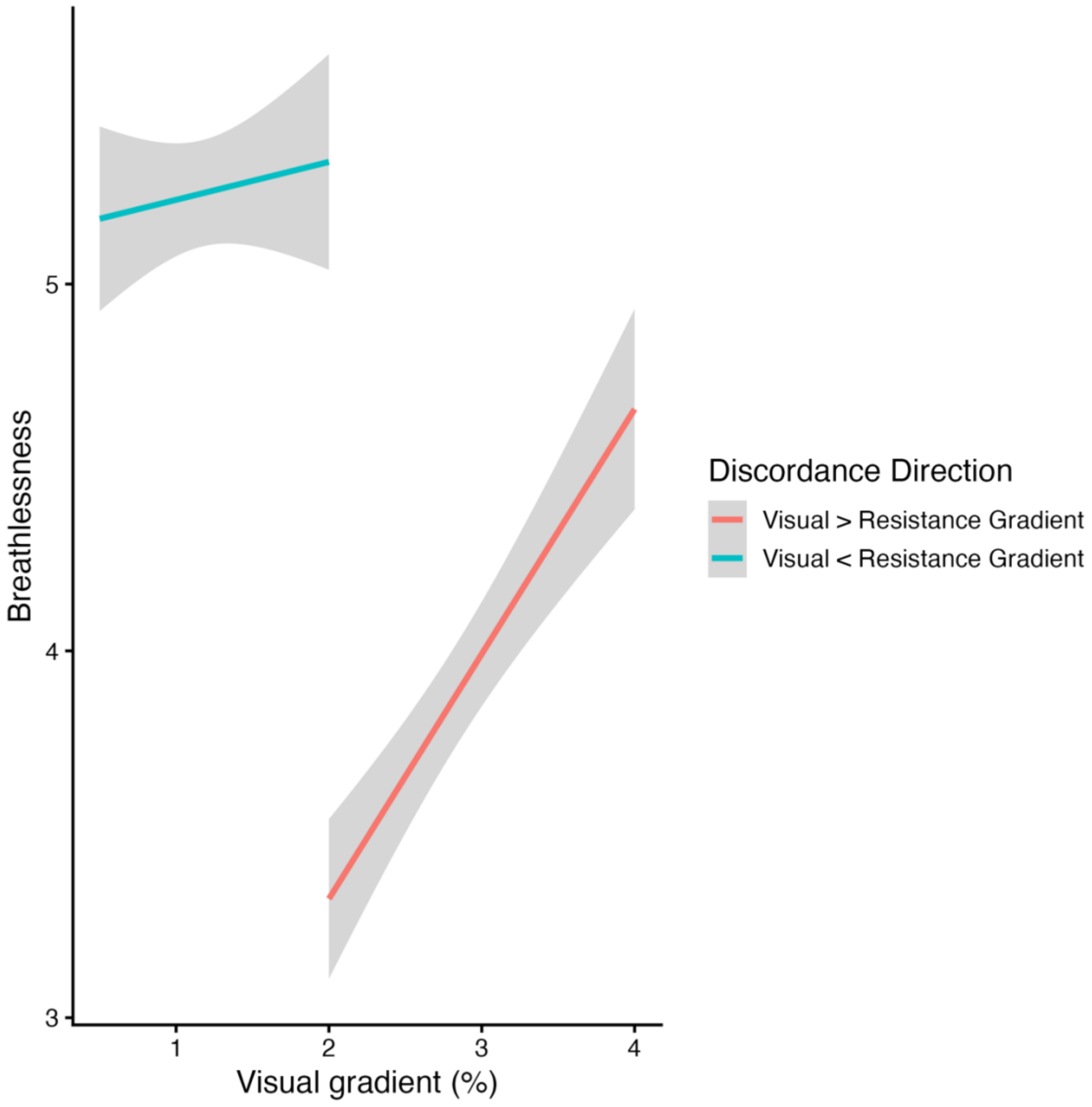


**Figure S3:** A visualisation of the relationship between expected effort (provided by visual gradient) and breathlessness using separate linear regression lines for each discordance condition; the shaded bands show 95% confidence intervals.

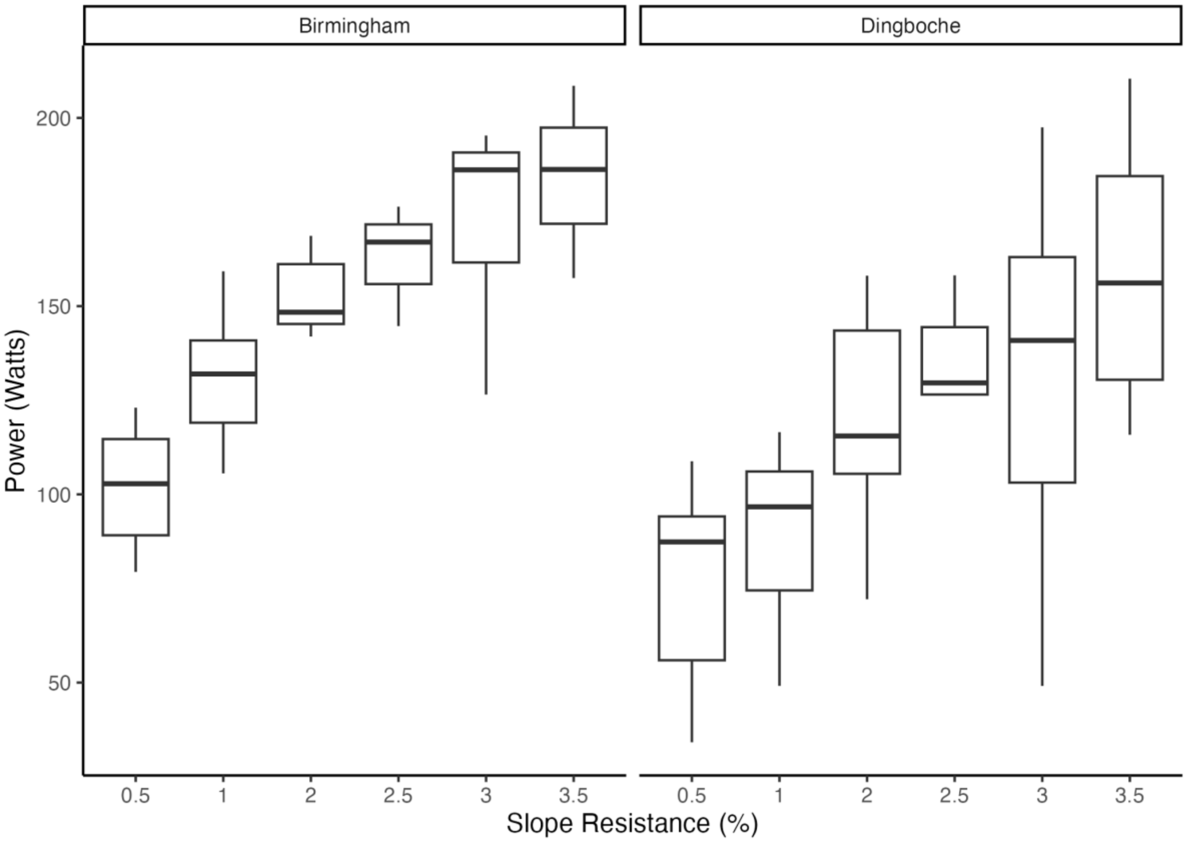


**Figure S4:** Power by resistance level compared for six paired participants between Birmingham (140m) and Dingboche (4410m).

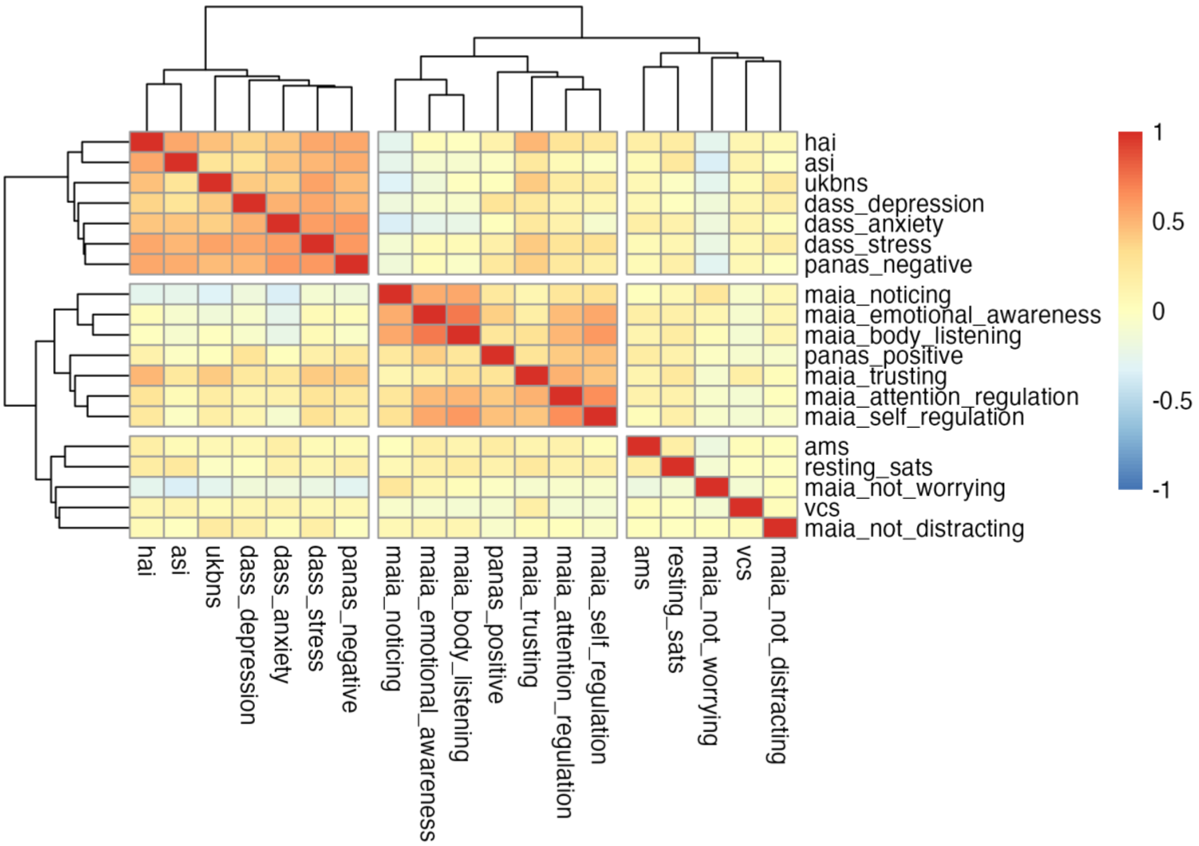



**Figure S5:** A heatmap showing Pearson’s correlation coefficient between Lake Louise AMS score, observed and self-reported measures of interoception, oxygen saturation, and psychological measures. The dendrogram shows three clusters identified through hierarchical cluster analysis, representing negative affect, positive body awareness, and a poorly correlated variables cluster.

** Health Anxiety Inventory (hai); Anxiety Sensitivity Index (asi); UK Biobank Neuroticism Scale (ukbns); Depression Anxiety Stress Scale (dass): depression, anxiety, and stress subscales; Positive and Negative Affect Scale (panas): positive and negative subscales; Multidimensional Assessment of Interoceptive Awareness (maia): noticing, emotional awareness, body listening, trusting, attention regulation, self-regulation, not worrying, and not distracting subscales; Lake Louise Acute Mountain Sickness Scale (ams); Visual Cue Susceptibility (vcs); resting oxygen saturation (resting sats).*
