## Supplementary material for "Determinants of exertional breathlessness at high altitude": Table S1/ S2/ S3/ S4/ S5/ S6/ S7/ S8/ S9/ S10/ S11/ S12/ S13/ S14/ S15/ S16

### Supplementary Tables

***Table S1.*** *A summary of the past medical history for the 42/113 participants in this study with one or more self-reported health conditions.*

| Condition | n | Condition | n |
|---|---|---|---|
| Cardiovascular | | Gastrointestinal | |
| Ischaemic heart disease | 1 | Previous abdominal surgery | 4 |
| Successful cardiac ablation | 1 | Inflammatory bowel disease | 3 |
| Previous pericarditis | 1 | Coeliac disease | 1 |
| Previous cardiac surgery | 2 | Gastroesophageal reflux disease | 1 |
| Metabolic | | Neurology | |
| Type two diabetes mellitus | 1 | Epilepsy | 1 |
| Hypertension | 4 | Stroke | 1 |
| Hyperlipidaemia | 4 | Migraine | 2 |
| Previous gestation diabetes | 1 | Previous neurosurgery | 1 |
| Hypothyroidism | 2 | Gynaecological | |
| Folate deficiency | 1 | Endometriosis | 1 |
| Atopy | | Previous gynaecological surgery | 1 |
| Asthma | 9 | Other | |
| Hayfever | 3 | Musculoskeletal injury | 3 |
| Food allergy | 2 | Anaemia | 3 |
| Psychiatry | | Previous alcohol excess | 1 |
| Anxiety | 2 | Long covid | 1 |
| Depression | 4 | Glaucoma | 1 |
| ADHD | 3 | Dermatological conditions | 2 |

***Table S2.*** *A summary of medication history for the 43 participants in this study who took one or more regular medications.*
**Excluding paracetamol or non-steroidal anti-inflammatory medications.*

| Medication | n |
| --- | --- |
| Nil | 70 |
| 5-alpha reductase inhibitor | 2 |
| 5-aminosalicyclic acid | 1 |
| ADHD medication | 2 |
| Oral diabetic medication | 1 |
| Antidepressant | 8 |
| Antiepileptic | 2 |
| Antihistamine | 4 |
| Antihypertensive | 5 |
| Antimicrobial | 3 |
| Benzodiazepine | 1 |
| Beta 2 agonist inhaler | 1 |
| Eye drops | 1 |
| Hormonal contraception | 4 |
| Leukotriene antagonist | 1 |
| Nasal steroid | 1 |
| Neuropathic analgesia | 1 |
| Proton pump inhibitor | 1 |
| Simple analgesia* | 2 |
| Statin | 7 |
| Steroid inhaler | 5 |
| Supplements/herbal remedies | 11 |
| Thyroxine | 2 |

***Table S3.*** *Summary results of all self-reported psychological questionnaires completed as part of this study.*

| **Questionnaire** | **Median (Q1 – Q3)** |
| --- | --- |
| Depression Anxiety Stress Scale (DASS-21) | |
| Depression | 2 (0– 4) |
| Anxiety | 6 (2 – 12) |
| Stress | 6 (2 – 10) |
| Anxiety Sensitivity Index (ASI) | 13 (9 – 21) |
| Health Anxiety Inventory (HAI-18) | 25 (21 – 28) |
| Multidimensional Assessment of Interoceptive Awareness 2 (MAIA-2) | |
| Noticing | 3.00 (2.25 – 4.00) |
| Not-Distracting | 3.00 (2.50 – 3.67) |
| Not-Worrying | 2.40 (2.00 – 2.60) |
| Attention Regulation | 3.29 (2.89 – 4.00) |
| Emotional Awareness | 3.40 (3.00 – 4.20) |
| Self-Regulation | 3.50 (2.75 – 4.00) |
| Body Listening | 2.67 (1.67 – 3.67) |
| Trusting | 4.00 (3.67 – 5.00) |
| Immersive tendencies questionnaire | |
| Focus | 22 (19 – 25) |
| Involvement | 17 (13 – 20) |
| Emotion | 13 (11 – 16) |
| Play | 6 (4 – 9) |
| Positive and Negative Affect Scales (PANAS) | |
| Positive | 42 (39 – 45) |
| Negative | 15 (13 – 19) |
| UK Biobank Neuroticism Scale (UKBNS) | 2.00 (1.00 – 4.36) |

***Table S4.*** *Simulation questionnaires completed following each test course, median (Q1 – Q3). P-value for paired Wilcoxon test.*

| Questionnaire | Discordant Course (n=104) | Very Discordant Course (n=106) | P-value |
| --- | --- | --- | --- |
| **Simulator Sickness Score** | | | |
| Nausea | 19.08 (9.54 – 31.00) | 28.62 (9.54 – 38.16) | 0.65 |
| Oculomotor | 15.16 (7.58 – 30.32) | 15.16 (7.58 – 30.32) | 0.31 |
| Disorientation | 13.92 (0 – 27.84) | 13.92 (0 – 27.84) | 0.85 |
| Total | 18.70 (11.22 – 38.34) | 20.57 (11.22 – 36.47) | 0.33 |
| Motion Sickness | 0 (0 – 0) | 0 (0 – 0) | 0.77 |
| **Presence Questionnaire** | | | |
| Realism | 34.00 (27.75 – 41.25) | 33.00 (28.00 – 39.00) | 0.87 |
| Possibility to act | 19.00 (16.00 – 23.00) | 20.00 (16.00 – 24.00) | 0.72 |
| Quality of interface | 17.00 (13.00 – 19.00) | 16.00 (13.25 – 19.00) | 0.03 |
| Possibility to examine | 14.50 (12.00 – 17.00) | 15.00 (12.00 – 18.00) | 0.56 |
| Self-evaluation of performance | 12.00 (10.00 – 13.00) | 12.00 (10.00 – 13.75) | 0.90 |

***Table S5.*** *Linear mixed-effects regression model looking at the **effect of prior cycling experience on perceived breathlessness**. Conditional $R2 = 0.78$ and marginal $R2 = 0.30$.*

Breathlessness ~ expected effort * cycling experience + actual effort + exercise duration + discordance direction + resting oxygen saturations + (random participant intercept)

| Variable | Effect estimate | Std. Error | 95% CI | *p*-value |
| --- | --- | --- | --- | --- |
| Expected effort | 0.20 | 0.07 | 0.05 , 0.34 | 0.006 |
| Cycling experience | -0.32 | 0.13 | -0.58, -0.06 | 0.017 |
| Expected effort x cycling experience | 0.04 | 0.03 | -0.02, 0.09 | 0.186 |
| Actual effort | 1.06 | 0.07 | 0.93, 1.20 | <0.001 |
| Exercise duration | 0.21 | 0.04 | 0.14, 0.29 | <0.001 |
| Visual < resistance gradient | 1.07 | 0.13 | 0.83, 1.32 | <0.001 |
| Resting oxygen saturations | -0.35 | 0.15 | -0.64, -0.06 | 0.019 |
| Intercept | 4.62 | 0.29 | 4.05, 5.20 | <0.001 |

***Table S6.*** *Linear mixed-effects regression model looking at the effect of **prior knowledge of the experimental design (BMRES members) on perceived breathlessness.** Conditional $R2 = 0.78$ and marginal $R2 = 0.31$.*

Breathlessness ~ expected effort * prior knowledge + actual effort + exercise duration + discordance direction + resting oxygen saturations + (random participant intercept)

| Variable | Effect estimate | Std. Error | 95% CI | *p*-value |
| --- | --- | --- | --- | --- |
| Expected effort | 0.24 | 0.10 | 0.05, 0.43 | 0.014 |
| No prior knowledge | 1.08 | 0.47 | 0.16, 2.00 | 0.022 |
| Expected effort x prior knowledge | 0.03 | 0.09 | -0.16, 0.21 | 0.779 |
| Actual effort | 1.05 | 0.07 | 0.92, 1.18 | <0.001 |
| Exercise duration | 0.22 | 0.04 | 0.14, 0.29 | <0.001 |
| Visual < resistance gradient | 1.08 | 0.13 | 0.84, 1.33 | <0.001 |
| Resting oxygen saturations | -0.29 | 0.15 | -0.58, 0.00 | 0.049 |
| Intercept | 3.08 | 0.45 | 2.20, 3.95 | <0.001 |

***Table S7.*** *Linear mixed-effects regression model of predictors of **exertional breathlessness** with LASSO-guided feature selection of questionnaire items. Conditional $R2 = 0.76$ and marginal $R2 = 0.36$.*

Breathlessness ~ expected effort + discordance direction + actual effort + exercise duration + gender + resting oxygen saturations + MAIA noticing + MAIA attention regulation + MAIA self-regulation + MAIA trusting + DASS anxiety + ASI + HAI + (random participant intercept)

| Variable | Effect estimate | Std. Error | 95% CI | *p*-value |
| --- | --- | --- | --- | --- |
| Expected effort | 0.25 | 0.05 | 0.15, 0.36 | <0.001 |
| Visual < resistance gradient | 1.05 | 0.13 | 0.80, 1.29 | 0.001 |
| Actual effort | 1.08 | 0.07 | 0.95, 1.22 | <0.001 |
| Exercise duration | 0.21 | 0.04 | 0.14, 0.28 | <0.001 |
| Gender (male) | -0.98 | 0.28 | -1.53, -0.42 | <0.001 |
| Resting oxygen saturations | -0.31 | 0.14 | -0.59, -0.04 | 0.024 |
| MAIA noticing | -0.22 | 0.16 | -0.53, 0.08 | 0.149 |
| MAIA attention regulation | 0.46 | 0.19 | 0.10, 0.82 | 0.013 |
| MAIA self-regulation | 0.35 | 0.18 | 0.00, 0.71 | 0.055 |
| MAIA trusting | -0.25 | 0.17 | -0.57, 0.08 | 0.137 |
| DASS anxiety | 0.23 | 0.16 | -0.08, 0.54 | 0.148 |
| ASI | 0.16 | 0.17 | -0.17, 0.48 | 0.342 |
| HAI | 0.11 | 0.18 | -0.25, 0.47 | 0.556 |
| Intercept | 4.66 | 0.24 | 4.20, 5.12 | <0.001 |

***Table S8.*** *Linear mixed-effects regression model of predictors of **exertional breathlessness following model optimisation** with stepwise backward elimination of LASSO-selected questionnaires via AIC. Conditional $R2 = 0.76$, marginal $R2 = 0.35$.*

Breathlessness ~ expected effort + discordance direction + actual effort + exercise duration + gender + resting oxygen saturations + MAIA attention regulation + MAIA self-regulation + MAIA trusting + DASS anxiety + (random participant intercept)

| Variable | Effect estimate | Std. Error | 95% CI | *p*-value |
| --- | --- | --- | --- | --- |
| Expected effort | 0.25 | 0.05 | 0.15, 0.36 | <0.001 |
| Visual < resistance gradient | 1.05 | 0.13 | 0.80, 1.29 | <0.001 |
| Actual effort | 1.08 | 0.07 | 0.95, 1.22 | <0.001 |
| Exercise duration | 0.21 | 0.04 | 0.14, 0.28 | <0.001 |
| Gender (male) | -0.98 | 0.29 | -1.54, -0.42 | <0.001 |
| Resting oxygen saturations | -0.36 | 0.14 | -0.63, -0.09 | 0.009 |
| MAIA attention regulation | 0.43 | 0.19 | 0.07, 0.79 | 0.020 |
| MAIA self-regulation | 0.32 | 0.18 | -0.04, 0.68 | 0.081 |
| MAIA trusting | -0.31 | 0.16 | -0.62, 0.00 | 0.049 |
| DASS anxiety | 0.25 | 0.14 | -0.03, 0.52 | 0.079 |
| Intercept | 4.46 | 0.24 | 2.28, 6.65 | <0.001 |

***Table S9.*** *Linear mixed-effects regression model for the relationship of **power output to pedal resistance gradient**. Conditional $R2 = 0.86$, marginal $R2 = 0.26$.*

Power ~ pedal resistance gradient * cycling experience + (random participant intercept)

| Variable | Effect estimate | Std. Error | 95% CI | *p*-value |
| --- | --- | --- | --- | --- |
| Pedal resistance gradient | 17.48 | 0.83 | 16.63, 18.34 | <0.001 |
| Cycling experience | 10.79 | 2.89 | 5.13, 16.45 | <0.001 |
| Pedal resistance gradient x cycling experience | -0.01 | 0.39 | -0.78, 0.76 | 0.981 |
| Intercept | 34.31 | 6.11 | 22.33, 46.30 | <0.001 |

***Table S10.** Linear mixed-effects regression model for relationship between **power output and expected effort**. Conditional $R2 = 0.82$ , marginal $R2 = 0.38$.*

Power ~ expected effort + discordance direction + gender + age + exercise duration + (random participant intercept)

| Variable | Effect estimate | Std. Error | 95% CI | *p*-value |
| --- | --- | --- | --- | --- |
| Expected effort | 9.08 | 0.86 | 7.39, 10.77 | <0.001 |
| Visual < resistance gradient | 43.68 | 1.73 | 40.30, 47.07 | <0.001 |
| Gender (male) | 35.79 | 5.44 | 25.13, 46.46 | <0.001 |
| Age | -10.58 | 2.63 | -15.75, -5.42 | <0.001 |
| Exercise duration | -1.97 | 0.62 | -3.19, -0.75 | 0.002 |
| Intercept | 44.57 | 4.36 | 36.91, 53.13 | <0.001 |

***Table S11.** Linear mixed-effects regression model investigating the role of **prior cycling experience** on the effect of expected effort on **power output**. Conditional $R2 = 0.82$ , marginal $R2 = 0.45$.*

Power ~ expected effort * cycling experience + discordance direction + gender + age + exercise duration + (random participant intercept)

| Variable | Effect estimate | Std. Error | 95% CI | *p*-value |
| --- | --- | --- | --- | --- |
| Expected effort | 9.08 | 0.86 | 7.39, 10.78 | <0.001 |
| Cycling experience | 10.45 | 2.47 | 5.61, 15.30 | <0.001 |
| Visual < resistance gradient | 43.69 | 1.73 | 40.30, 47.07 | <0.001 |
| Gender (male) | 32.57 | 5.10 | 22.56, 45.59 | <0.001 |
| Age | -11.66 | 2.46 | -16.48, -6.83 | <0.001 |
| Exercise duration | -1.96 | 0.62 | -3.18, -0.74 | 0.002 |
| Expected effort x cycling experience | 0.21 | 0.50 | -0.78, 1.19 | 0.678 |
| Intercept | 46.63 | 4.09 | 38.60, 54.66 | <0.001 |

***Table S12.*** *Linear mixed-effects regression model investigating the role of **prior knowledge of the experimental design (BMRES members)** on the effect of expected effort on **power output.** Conditional $R2 = 0.82$, marginal $R2 = 0.39$.*

Power ~ expected effort * prior knowledge + discordance direction + gender + age + exercise duration + (random participant intercept)

| Variable | Effect estimate | Std. Error | 95% CI | *p*-value |
|---|---|---|---|---|
| Expected effort | 5.14 | 1.62 | 1.97, 8.32 | 0.002 |
| No prior knowledge | -10.79 | 8.43 | -27.33, 5.75 | 0.201 |
| Visual < resistance gradient | 43.69 | 1.72 | 40.32, 47.07 | <0.001 |
| Gender (male) | 35.48 | 5.40 | 24.88, 46.08 | <0.001 |
| Age | -10.11 | 2.64 | -15.30, -4.93 | <0.001 |
| Exercise duration | -1.94 | 0.62 | -3.16, -0.73 | 0.002 |
| Expected effort x non-BMRES | 4.46 | 1.55 | 1.41, 7.50 | 0.004 |
| Intercept | 54.38 | 8.81 | 37.09, 71.67 | <0.001 |

***Table S13.*** *Linear mixed-effects regression model of the **effect of ascent to high altitude on power output**. Conditional $R2 = 0.80$, Marginal $R2 = 0.49$.*

Power ~ pedal resistance gradient + location + (random participant intercept)

| Variable | Effect estimate | Std. Error | 95% CI | *p*-value |
|---|---|---|---|---|
| Pedal resistance gradient | 25.43 | 1.73 | 22.01, 28.86 | <0.001 |
| Location (high altitude) | -33.01 | 3.91 | -40.76, -25.27 | <0.001 |
| Intercept | 97.22 | 10.20 | 77.04, 117.41 | <0.001 |

***Table S14.*** *Linear mixed-effects regression model of predictors of exertional **leg fatigue**. Conditional $R2 = 0.80$, marginal $R2 = 0.23$.*

Leg fatigue ~ expected effort + discordance direction + actual effort + exercise duration + gender + (random participant intercept)

| Variable | Effect estimate | Std. Error | 95% CI | *p*-value |
|---|---|---|---|---|
| Expected effort | 0.19 | 0.05 | 0.09, 0.30 | <0.001 |
| Visual < resistance gradient | 1.02 | 0.16 | 0.77, 1.27 | <0.001 |
| Actual effort | 1.02 | 0.07 | 0.88, 1.16 | <0.001 |
| Exercise duration | 0.30 | 0.04 | 0.23, 0.37 | <0.001 |
| Gender (male) | -1.27 | 0.35 | -1.96, -0.58 | <0.001 |
| Intercept | 4.35 | 0.29 | 3.78, 4.91 | <0.001 |

***Table S15.*** *Linear mixed-effects regression model used to calculate **visual cue susceptibility**, as each participant’s estimated regression slope.*

Breathlessness ~ expected effort + discordance direction + actual effort + exercise duration + (random participant intercept and slope)

| Variable | Effect estimate | Std. Error | 95% CI | *p*-value |
| --- | --- | --- | --- | --- |
| Expected effort | 0.25 | 0.06 | 0.14, 0.36 | <0.001 |
| Visual < resistance gradient | 1.03 | 0.12 | 0.78, 1.27 | <0.001 |
| Actual effort | 1.11 | 0.07 | 0.97, 1.24 | <0.001 |
| Exercise duration | 0.22 | 0.04 | 0.15, 0.30 | <0.001 |
| Intercept | 4.07 | 0.16 | 3.74, 4.39 | <0.001 |

***Table S16.*** *Linear regression model for Lake Louise **acute mountain sickness (AMS)** score using LASSO-selected variables: $R2=0.13$, adjusted $R2=0.08$, $F(6,104)=2.53$, $p=0.025$.*

Lake Louise AMS score ~ resting oxygen saturation + DASS anxiety + MAIA not worrying + MAIA emotional awareness + health anxiety inventory + PANAS positive

| Variable | Effect estimate | Std. Error | 95% CI | *p*-value |
| --- | --- | --- | --- | --- |
| Resting Oxygen Saturation | -0.12 | 0.11 | -0.36, 0.11 | 0.296 |
| DASS anxiety | 0.19 | 0.12 | -0.07, 0.46 | 0.152 |
| MAIA Not Worrying | 0.20 | 0.13 | -0.03, 0.44 | 0.091 |
| MAIA Emotional Awareness | -0.20 | 0.13 | -0.46, 0.06 | 0.125 |
| Health Anxiety Inventory | 0.04 | 0.13 | -0.22, 0.30 | 0.771 |
| PANAS Positive | -0.12 | 0.12 | -0.37, 0.12 | 0.330 |
| Intercept | 0.91 | 0.11 | 0.69, 1.13 | <0.001 |
